# Family caregivers’ attributional understanding of dementia-related behaviors: Latent classes and associations with depressive symptoms and caregiver burden

**DOI:** 10.64898/2026.12.10.26370179

**Authors:** Riko Nakayama, Tomoko Wakui, Suguru Okubo, Shuichi Awata

## Abstract

**Objectives:** This study aimed to identify patterns of attributional understanding among family caregivers of people with cognitive decline and examine their associations with caregivers’ depressive symptoms and perceived caregiving burden.

**Methods:** Sixteen items assessing dementia-related and person-related attributions were developed based on qualitative interviews with 23 family caregivers and employed in a cross-sectional questionnaire survey conducted in Japan. Data from 1,611 family caregivers were analyzed using latent class analysis (LCA). Hierarchical multiple regression analyses were conducted to examine the associations between latent class membership and caregiver outcomes after adjusting for sociodemographic and caregiving-related covariates.

**Results:** Three latent classes were identified: dementia-oriented, dual-attribution, and neutral-attribution. Caregivers in the dementia-oriented class, who tended to endorse dementia-related attributions while rejecting person-related attributions, reported significantly lower depressive symptoms and perceived caregiving burden than those in the other two classes after adjusting for covariates. The additional variance explained by latent class membership was small for both outcomes.

**Conclusion:** Family caregivers’ attributional understanding may involve distinct combinations of dementia-related and person-related attributions. Examining these patterns, rather than individual attributional directions alone, may afford a more nuanced understanding of caregivers’ psychological well-being.

## 1. INTRODUCTION

Understanding the perspectives and experiences of people with dementia is a key principle of providing support (Brooker, 2003; Kitwood & Brooker, 2019). However, family caregivers often experience uncertainty about how to understand and respond to the associated behavioral changes (Jeran et al., 2026). In a systematic review examining why family caregivers experience difficulties in managing behavioral and psychological symptoms of dementia (BPSD), Feast et al. (2016) identified misunderstandings about the meaning of behaviors as one of the main reasons caregivers perceive these behaviors as challenging. Similarly, qualitative research suggests that difficulties in making sense of changes in people with dementia are linked to caregivers’ emotional distress and struggles to adjust to these changes (Stokes et al., 2014). Accordingly, examining how family caregivers make sense of behavioral changes may be important for understanding their caregiving experiences and psychological distress.

One aspect of making sense of behavioral changes is understanding why they occur. This aspect of understanding has been examined in dementia caregiving research (Polk, 2005; Tarrier et al., 2002) from the perspective of attribution theory (e.g., (Heider, 1958). Previous research has linked caregivers’ causal interpretations of behavioral changes to their responses toward the person with dementia, including patience, frustration, criticism, and warmth (Polk, 2005; Tarrier et al., 2002). These interpretations have also been associated with caregivers’ own psychological well-being. Specifically, greater caregiver strain has been associated with attributions to causes perceived as specific to or controllable by the person with Alzheimer’s disease (Tarrier et al., 2002), while greater caregiver burden has been associated with attributions of depressive behaviors to the person’s character or intentions among family caregivers of older adults with depression (Polenick & Martire, 2013). Furthermore, perceiving behaviors as willful or manipulative has been associated with greater caregiver resentment and depressive symptoms (Martin-Cook et al., 2003). Caregivers’ causal interpretations of behavioral changes may therefore be important for understanding not only their responses toward the person with dementia but also their own psychological well-being.

Family caregivers attribute behavioral changes in people with dementia to a range of factors (Polenick et al., 2018; Singleton et al., 2017). Caregivers may interpret behavioral changes in terms of the person’s premorbid personality or perceived intentions rather than solely as manifestations of dementia (Iguchi, 2007; Polenick et al., 2018; Polk, 2005). For example, in a qualitative study of changes in social functioning, family caregivers sometimes explained reduced social engagement in terms of the person’s longstanding personality or personal choice (Singleton et al., 2017). Similarly, family caregivers identified dementia-related changes as one cause of behavioral symptoms while sometimes viewing those behaviors as partly within the person’s control (Polenick et al., 2018).

Explanations that attribute behavioral changes to dementia and those that attribute them to the person’s characteristics or intentions are not necessarily mutually exclusive. Qualitative studies have shown that family caregivers may consider multiple causal explanations, including those related to dementia and the person’s own characteristics or choices, when interpreting changes in people with dementia (Polenick et al., 2018; Singleton et al., 2017). Furthermore, caregivers’ attributions may differ depending on the type of behavioral change (Tarrier et al., 2002). However, less is known about how different attributional explanations are combined within individual caregivers across different behaviors. Such configurations may reflect individual differences in how caregivers interpret behavioral changes that cannot be fully captured by examining attributional dimensions separately. Identifying these patterns may allow for a more nuanced examination of the associations between caregivers’ causal interpretations of behavioral changes and their psychological well-being.

In the present study, we use the term attributional understanding to refer to family caregivers’ endorsement of causal explanations for specific behavioral changes. We focus on dementia-related attributions and person-related attributions because family caregivers may draw on both their understanding of dementia and their knowledge of the person when interpreting behavioral changes. Dementia-related attributions refer to explanations based on the effects of dementia. Person-related attributions encompass explanations based on longstanding personality or perceived intentions. Personality and intentions are conceptually distinct, but both reflect interpretations grounded in how caregivers understand the individual. For each behavioral change, caregivers could endorse either explanation or both.

We used latent class analysis (LCA) to identify groups of family caregivers of people with cognitive decline who showed similar patterns of endorsing dementia-related and person-related attributions across multiple behavioral changes. We then examined whether latent class membership was associated with caregivers’ depressive symptoms and perceived caregiving burden after adjusting for relevant covariates.

## 2. METHODS

### 2.1 Study Design

This study used a sequential two-phase exploratory design consisting of a qualitative item-development phase and a cross-sectional quantitative survey phase. In the item-development phase, semi-structured interview data collected from family caregivers were analyzed to examine how caregivers interpreted behavioral changes in people with dementia. The findings, together with previous research, informed the development of items assessing dementia-related and person-related attributions.

In the quantitative survey phase, the resulting items were administered in an online survey of family caregivers in Japan in 2023. Latent class analysis was conducted to identify patterns of responses to the attributional items. Hierarchical multiple regression analyses were then conducted to examine associations of latent class membership with caregivers’ depressive symptoms and perceived caregiver burden after adjusting for relevant covariates.

### 2.2 Development of Attributional Understanding Items

#### 2.2.1 Qualitative Interviews and Analysis

Between 2022 and 2023, we conducted semi-structured interviews with 23 family caregivers of older adults with suspected or diagnosed dementia. The mean age of caregivers was 61.08 years (*SD* = 10.11). Caregivers were daughters (*n* = 10), adult daughter in law (*n* = 5), wives (*n* = 4), husbands (*n* = 2), and sons (*n* = 2). The interviews explored caregivers’ experiences of communicating with the person they cared for, including how they made sense of changes in the person’s speech and behavior during everyday interactions. Participants were recruited through personal referrals, dementia cafés, family caregiver support groups, and posters displayed in a hospital affiliated with one of the coauthors. Interviews took place in person or online. Each participant was interviewed one to four times, and each interview lasted approximately 90 to 120 minutes. With participants’ consent, the interviews were audio-recorded and transcribed verbatim. To inform item development, we used inductive qualitative content analysis (Elo & Kyngäs, 2008) to examine how caregivers interpreted the causes of changes in the person’s speech and behavior. We identified transcript excerpts describing these interpretations and treated them as meaning units. The first author used open coding to capture caregivers’ explanations. Codes were compared, grouped into categories, and organized at a higher level of abstraction through an iterative process. The categorization and qualitative analysis findings were reviewed and discussed by a research team including the first author.

#### 2.2.2 Attributional Understanding Item Generation and Review

The interview analysis identified two main types of explanations for behavioral changes: that they were attributable to dementia or to the person’s personality or intentions. Some caregivers offered both explanations for the same behavior, and some expressed uncertainty about its cause. Drawing on these findings and prior research (Polk, 2005; Iguchi, 2007), we developed pairs of statements that offered dementia-related and person-related attributions for the same behavioral change. The statements were designed to be rated independently, allowing caregivers to endorse both explanations for a given behavior.

We selected the behavioral changes covered by the items based on the interview findings, with reference to common behavioral changes described in existing measures, including the Dementia Behavior Disturbance Scale (DBD) (Baumgarten et al., 1990; Mizoguchi et al., 1993)and the BPSD+Q (Naito, 2018), as well as information on the stages of Alzheimer’s disease provided by the Alzheimer’s Association (n.d.). Each item included a neither agree nor disagree, response option, allowing respondents to indicate a neutral or indeterminate position.

Six family caregivers and two experts, one in qualitative research and the other in caregiver research, reviewed the draft items for clarity, consistency of interpretation, and potential psychological burden for respondents. We revised the wording based on their feedback and selected 16 items comprising 8 pairs for the quantitative survey. The final items are presented in Appendix 1 and were used as indicators in the latent class analysis.

### 2.3 Quantitative Phase

#### 2.3.1. Participants and procedure

The questionnaire survey was conducted in March 2023 as part of a collaborative research project on family caregivers. Participants were recruited through an online survey company. Eligible participants were family caregivers aged 20 years or older who reported providing care for a community-dwelling adult aged 65 years or older who had been certified as requiring long-term care under Japan’s long-term care insurance system.

A total of 3,256 individuals responded to the survey, of whom 2,030 caregivers reported that the care recipient had symptoms of dementia. Among these respondents, 1,930 had complete data on the 16 attributional understanding items. The final analytic sample comprised 1,611 participants with complete data on all 16 attributional understanding items, both outcome measures, and all eight covariates. This sample was used for both the latent class analysis and regression analyses.

#### 2.3.2 Measures

The attributional understanding items comprised eight pairs of items, with each pair assessing dementia-related and person-related attributions for the same behavioral change. Responses were classified into three categories for analysis: 1 = agreement (strongly agree or somewhat agree), 2 = neither agree nor disagree, 3 = disagreement (somewhat disagree or strongly disagree). Each item was treated as a categorical indicator.

The two outcome variables were caregivers’ depressive symptoms and perceived caregiver burden. Depressive symptoms were measured using the 20-item Japanese version of the Center for Epidemiologic Studies Depression Scale (CES-D) (Shima et al., 1985). Items were scored from 0 to 3, with positively worded items reverse-coded. Total scores ranged from 0 to 60, with higher scores indicating more severe depressive symptoms. Cronbach’s α was .90 in the present study. Perceived caregiver burden was measured using the 22-item Japanese version of the Zarit Burden Interview (J-ZBI) (Arai et al., 1997). Items were scored from 0 to 4, with total scores ranging from 0 to 88. Higher scores indicated greater perceived caregiving burden. Cronbach’s α was .95 in the present study.

##### Covariates

Caregiver age was analyzed as a continuous variable, and sex was categorized as female or male. Caregiving duration was defined as the time since the care recipient began requiring care and was analyzed in five categories (less than 1 year, 1 to less than 3 years, 3 to less than 5 years, 5 to less than 10 years, and 10 years or longer). Care recipients were classified by their relationship to the caregiver (mother, father, spouse, parent-in-law, or other). Co-residence was coded according to whether the caregiver and care recipient lived together.

Care recipients’ independence in activities of daily living (ADL) and instrumental activities of daily living (IADL) was assessed using 12 items based on established measures (Katz et al., 1963; Lawton & Brody, 1969). The items covered six basic activities (bathing, dressing, toileting, mobility, continence, and feeding) and six instrumental activities (meal preparation, shopping, cleaning, medication management, financial management, and going out). Each item was scored from 0 (complete assistance required) to 2 (no assistance required), with total scores ranging from 0 to 24. Higher scores indicated greater independence.

The frequency of behavioral and psychological symptoms of dementia (BPSD) was assessed using the 13-item Japanese short version of the Dementia Behavior Disturbance Scale (Machida, 2012), with modified response options ranging from 0 (never) to 5 (almost every day). Total scores ranged from 0 to 65, with higher scores indicating more frequent symptoms.

Reported diagnosis status was coded as 1 if the caregiver reported that the care recipient had received a diagnosis of dementia, mild cognitive impairment (MCI), or another specified diagnosis from a medical institution, and as 0 if the caregiver reported no diagnosis.

#### 2.3.3 Data analysis Latent class analysis

Latent class analysis was conducted using R version 4.4.3 and the poLCA package (Linzer & Lewis, 2011). Sixteen items assessing family caregivers’ attributional understanding of behavioral changes were used as categorical indicator variables. Models with one to six classes were estimated sequentially using maximum likelihood estimation. To reduce the likelihood of convergence to local maxima, each model was estimated using 500 random starts. The maximum number of iterations was set to 3,000, and the convergence tolerance was set to 1 × 10^-5^. A random seed was set for reproducibility.

The number of classes was determined by considering statistical fit indices, class sizes, classification quality, and substantive interpretability. AIC and BIC were used to assess model fit, while entropy and average posterior classification probabilities were used to evaluate classification quality. The final model was selected by considering these criteria together, including the parsimony and interpretability of the resulting class structure.

After the selection of the final model, participants were assigned to the class for which they had the highest posterior membership probability. The resulting assigned class variable was used as a categorical predictor in subsequent regression analyses.

##### Comparisons of Participant Characteristics Across Classes

Differences in caregiver and care recipient characteristics across latent classes were examined using Welch’s analysis of variance for continuous variables and Pearson’s chi-square tests for categorical variables. Post hoc comparisons for continuous variables were conducted using the Games–Howell test. Pairwise comparisons of proportions were performed with Holm adjustment. Pairwise comparisons of the overall distribution of relationships were conducted using Fisher’s exact tests with Holm adjustment.

##### Regression Analyses

Hierarchical multiple linear regression analyses were conducted to examine whether latent class membership was associated with caregivers’ depressive symptoms and perceived caregiving burden. In Step 1, eight covariates were entered: caregiver age, sex, care recipients’ ADL/IADL, BPSD frequency score, reported diagnosis status, duration of caregiving, relationship to the care recipient, and co-residence status. In Step 2, latent class membership was added to the model. Latent class membership was treated as a categorical variable, with Class 1 (the dementia-oriented class) used as the reference category. The same analytic sample was used for both outcome models and both steps of the regression analyses. A two-tailed *p*-value of less than .05 was considered statistically significant.

Multicollinearity was assessed using adjusted generalized variance inflation factors adjusted for degrees of freedom (GVIFs). Heteroscedasticity was assessed using the Breusch–Pagan test. Coefficient tests and 95% confidence intervals were calculated using heteroscedasticity-consistent robust standard errors (HC3). The overall contribution of latent class membership was assessed using HC3-robust *F* tests. Changes in explained variance (Δ*R*²) and Cohen’s *f*² were calculated to evaluate the additional explanatory contribution of latent class membership. Adjusted estimated marginal means were calculated for each latent class, and pairwise comparisons were conducted using Bonferroni correction.

##### Ethical considerations

Ethical approval for this study was obtained from the Tokyo Metropolitan Institute for Geriatrics and Gerontology Institutional Review Board, No.R21_076. Informed consent was obtained from all participants.

## 3. RESULTS

### 3.1 Sample Characteristics

The mean age of caregivers was 55.8 years (SD = 10.7), and 50.9% were women. Care recipients were most commonly caregivers’ mothers (53.0%), followed by fathers (19.7%). The mean age of care recipients was 85.7 years (SD = 7.3), and 74.5% were reported by caregivers to have received a diagnosis of dementia or mild cognitive impairment (MCI).

### 3.3 Latent Class Model Selection

Model fit indices and classification quality measures are presented in Table 1.

**Table 1.**
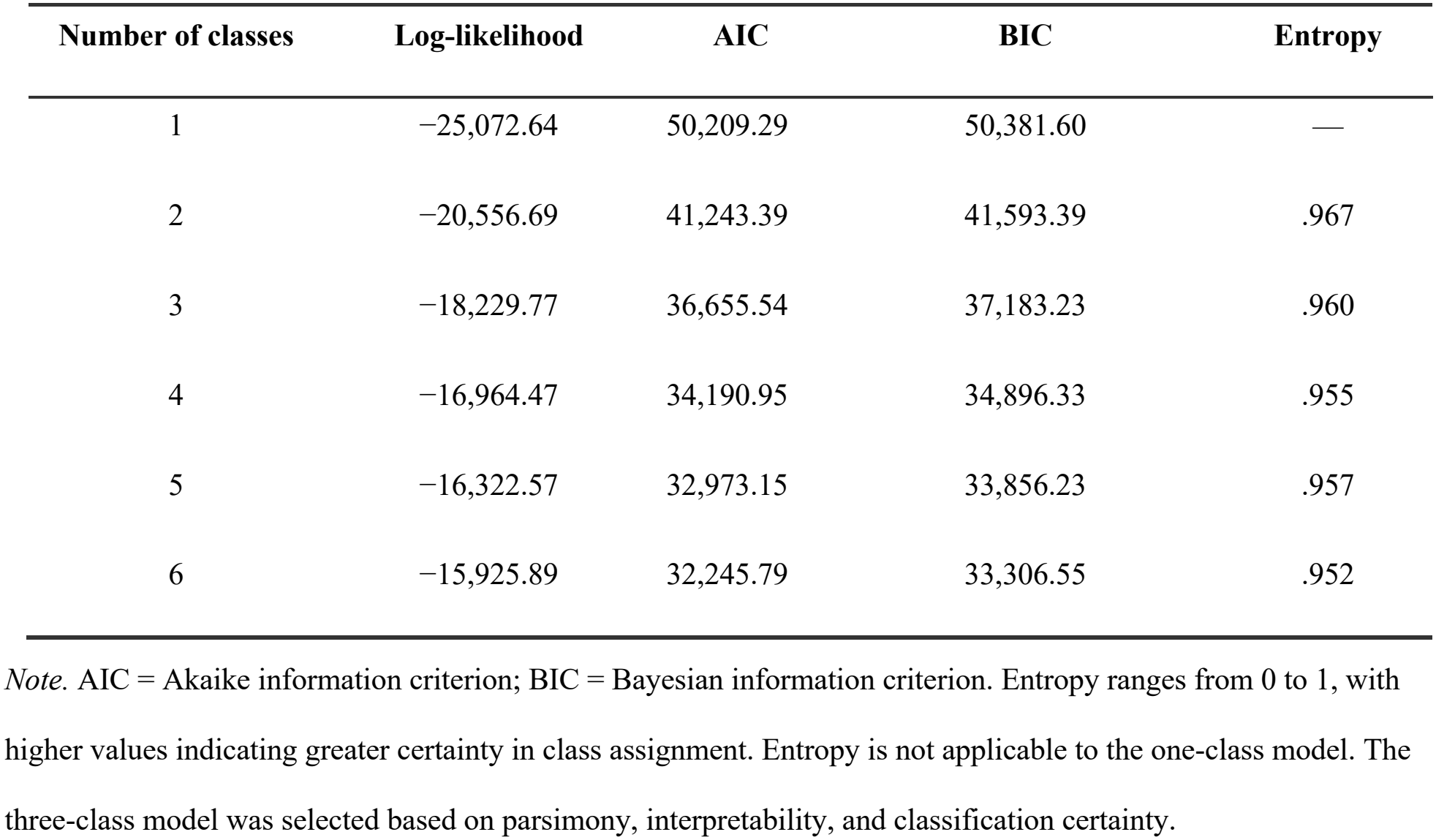
Goodness-of-Fit Statistics for Latent Class Models (*N* = 1,611)

Both the AIC and BIC decreased as the number of classes increased, reaching their lowest values in the six-class model. Inspection of the item-response probabilities indicated that the three-class model distinguished three interpretable patterns characterized by different combinations of responses across the two sets of attribution items. Models with four to six classes identified additional response patterns. Considering the study’s aim of identifying broad patterns of attributional understanding, together with parsimony, substantive interpretability, and classification certainty, the three-class model was retained for subsequent analysis.

In the three-class model, Class 1 comprised 699 participants (43.4%), Class 2 comprised 332 (20.6%), and Class 3 comprised 580 (36.0%). Entropy was .960, and the average posterior classification probabilities ranged from .974 to .987, indicating high classification certainty.

### 3.4 Characteristics of the Latent Classes

Table 2 presents the class-specific conditional response probabilities for the 16 attributional understanding items in the final three-class model. The three classes exhibited distinct patterns of responses to the dementia-related attribution and person-related attribution items.

**Table 2.** Class-Specific Conditional Response Probabilities for Attributional Understanding Items.

| **Item** | **Class 1** |  |  | **Class 2** |  |  | **Class 3** |  |  |
|  | Agree (1) | Neutral (2) | Disagree (3) | Agree (1) | Neutral (2) | Disagree (3) | Agree (1) | Neutral (2) | Disagree (3) |
|---|---|---|---|---|---|---|---|---|---|
| Item 1 | 0.706 | 0.077 | 0.217 | 0.891 | 0.078 | 0.030 | 0.417 | 0.398 | 0.185 |
| Item 2 | 0.840 | 0.059 | 0.101 | 0.976 | 0.024 | 0.001 | 0.559 | 0.332 | 0.109 |
| Item 3 | 0.737 | 0.118 | 0.146 | 0.943 | 0.048 | 0.009 | 0.434 | 0.433 | 0.134 |
| Item 4 | 0.526 | 0.161 | 0.313 | 0.892 | 0.089 | 0.019 | 0.307 | 0.492 | 0.201 |
| Item 5 | 0.734 | 0.088 | 0.179 | 0.938 | 0.056 | 0.006 | 0.381 | 0.475 | 0.144 |
| Item 6 | 0.517 | 0.187 | 0.296 | 0.882 | 0.103 | 0.015 | 0.329 | 0.504 | 0.166 |
| Item 7 | 0.730 | 0.104 | 0.167 | 0.943 | 0.054 | 0.003 | 0.448 | 0.433 | 0.119 |
| Item 8 | 0.776 | 0.089 | 0.134 | 0.931 | 0.061 | 0.009 | 0.538 | 0.368 | 0.094 |
| Item 9 | 0.060 | 0.087 | 0.853 | 0.920 | 0.064 | 0.015 | 0.257 | 0.588 | 0.155 |
| Item 10 | 0.015 | 0.037 | 0.948 | 0.927 | 0.062 | 0.011 | 0.187 | 0.664 | 0.150 |
| Item 11 | 0.026 | 0.070 | 0.904 | 0.933 | 0.062 | 0.005 | 0.204 | 0.692 | 0.104 |
| Item 12 | 0.040 | 0.095 | 0.866 | 0.913 | 0.080 | 0.007 | 0.210 | 0.705 | 0.086 |
| Item 13 | 0.025 | 0.036 | 0.939 | 0.908 | 0.092 | 0.000 | 0.223 | 0.689 | 0.087 |
| Item 14 | 0.058 | 0.102 | 0.841 | 0.927 | 0.063 | 0.009 | 0.212 | 0.671 | 0.116 |
| Item 15 | 0.034 | 0.048 | 0.918 | 0.920 | 0.065 | 0.015 | 0.202 | 0.698 | 0.100 |
| Item 16 | 0.031 | 0.027 | 0.942 | 0.899 | 0.078 | 0.023 | 0.204 | 0.644 | 0.152 |

*Note*. Values are conditional response probabilities from the three-class latent class model (*N* = 1,611). Column headings indicate the original five-point response categories: Agree (1–2), Neutral (3), and Disagree (4–5), recoded to three categories for analysis. Items 1–8 assess dementia-related attribution; Items 9–16 assess person-related attribution. Class 1 = dementia-oriented class (*n* = 699); Class 2 = dual-attribution class (*n* = 332); Class 3 = neutral-attribution class (*n* = 580). Item numbers correspond to Appendix 1.

Class 1 showed relatively high probabilities of agreement with dementia-related attribution items (0.517–0.840) and high probabilities of disagreement with person-related attribution items (0.841–0.948). This pattern was labelled the dementia-oriented class because it indicated a tendency to attribute dementia-related behaviors to dementia rather than to the person’s intentions or personality.

Class 2 showed consistently high probabilities of agreement with both dementia-related (0.882–0.976) and person-related attribution items (0.899–0.933). This pattern was labelled the dual-attribution class because it indicated a tendency to attribute dementia-related behaviors to both dementia and the person’s intentions or personality.

Class 3 showed a mixture of agreement (0.307–0.559) and neutral responses (0.332–0.504) to dementia-related attribution items, whereas neutral responses predominated for person-related attribution items (0.588–0.705). In contrast to Class 2, which showed high agreement with both attributional directions, Class 3 showed less consistent agreement with dementia-related attributions and predominantly neutral responses to person-related attributions. This pattern was therefore labelled in the neutral-attribution class.

### 3.5 Class Differences in Sociodemographic and Caregiving-Related Characteristics

Table 3 presents the sociodemographic and caregiving-related characteristics by latent class. Caregivers and care recipients in the dementia-oriented class (Class 1) were significantly older than those in the other two classes. The dual-attribution class (Class 2) had significantly higher BPSD frequency scores than the other two classes. The neutral-attribution (Class 3) had significantly higher ADL/IADL scores than Class 1 and a lower proportion of care recipients diagnosed with dementia or MCI than Classes 1 and 2.

**Table 3.** Characteristics of family caregivers and care recipients by latent class (*N* = 1,611)

| **Variable** | **Class 1<br>(n = 699)** | **Class 2<br>(n = 332)** | **Class 3<br>(n = 580)** | ***p*** | **Post hoc comparisons** |
|---|---|---|---|---|---|
| **Continuous variables** |  |  |  |  |  |
| Caregiver age | 56.80 (9.99) | 54.58 (11.30) | 55.19 (11.06) | 0.002 | 1 > 2, 1 > 3 |
| Care recipient age | 86.49 (6.93) | 85.23 (7.48) | 85.09 (7.47) | < .001 | 1 > 2, 1 > 3 |
| ADL/IADL score | 8.64 (5.68) | 8.85 (6.03) | 9.76 (6.02) | 0.002 | 3 > 1 |
| BPSD frequency score | 24.66 (12.49) | 33.84 (15.88) | 25.27 (12.84) | < .001 | 2 > 1, 2 > 3 |
| CES-D | 16.72 (10.38) | 22.52 (12.78) | 18.48 (9.88) |  |  |
| ZBI | 34.96 (19.34) | 46.41 (23.19) | 38.49 (20.00) |  |  |
| **Categorical variables** |  |  |  |  |  |
| Caregiver sex |  |  |  | < .001 | 1 > 3 (female) |
| Female | 389 (55.7) | 171 (51.5) | 260 (44.8) |  |  |
| Male | 310 (44.3) | 161 (48.5) | 320 (55.2) |  |  |
| Diagnosis status |  |  |  | < .001 | 1 > 3, 2 > 3 (diagnosed) |
| Undiagnosed | 163 (23.3) | 63 (19.0) | 184 (31.7) |  |  |
| Diagnosed | 536 (76.7) | 269 (81.0) | 396 (68.3) |  |  |
| Duration of caregiving |  |  |  | 0.497 | — |
| Less than 1 year | 90 (12.9) | 38 (11.4) | 69 (11.9) |  |  |
| 1 to less than 3 years | 191 (27.3) | 102 (30.7) | 189 (32.6) |  |  |
| 3 to less than 5 years | 193 (27.6) | 90 (27.1) | 151 (26.0) |  |  |
| 5 to less than 10 years | 158 (22.6) | 71 (21.4) | 132 (22.8) |  |  |
| 10 years or more | 67 (9.6) | 31 (9.3) | 39 (6.7) |  |  |
| Relationship to the care recipient |  |  |  | 0.024 | 1 vs. 2† |
| Mother | 399 (57.1) | 161 (48.5) | 294 (50.7) |  |  |
| Father | 123 (17.6) | 81 (24.4) | 113 (19.5) |  |  |
| Spouse | 25 (3.6) | 12 (3.6) | 25 (4.3) |  |  |
| Parent-in-law | 94 (13.4) | 60 (18.1) | 93 (16.0) |  |  |
| Other | 58 (8.3) | 18 (5.4) | 55 (9.5) |  |  |
| Living arrangement |  |  |  | 0.368 | — |
| Living together | 435 (62.2) | 216 (65.1) | 350 (60.3) |  |  |
| Living separately | 264 (37.8) | 116 (34.9) | 230 (39.7) |  |  |

Note. Values are presented as mean (SD) for continuous variables and n (%) for categorical variables. Percentages were calculated within each latent class. Differences among classes were examined using Welch's analysis of variance for continuous variables and Pearson's chi-square tests for categorical variables. Post hoc comparisons for continuous variables were conducted using the Games–Howell test. Pairwise comparisons of proportions were performed with Holm adjustment. Pairwise comparisons of the overall distribution of relationships were conducted using Fisher's exact tests with Holm adjustment. Only statistically significant post hoc comparisons (*p* < .05) are presented. † The overall distribution of relationships differed significantly between Classes 1 and 2 (Holm-adjusted *p* = .022), but no individual relationship category showed a statistically significant difference after Holm adjustment.

### 3.6 Associations Between Latent Class Membership and Caregiver Outcomes

Hierarchical multiple regression analyses examined the associations of latent class membership with depressive symptoms (CES-D) and perceived caregiver burden (J-ZBI), adjusting for eight covariates (Table 4). All adjusted GVIF values were below 1.23, suggesting no substantial multicollinearity. Latent class membership was associated with both CES-D scores (HC3-robust *F* (2, 1594) = 8.93, *p* < .001) and J-ZBI scores (HC3-robust *F* (2, 1594) = 10.50, *p* < .001). However, the additional explained variance was small for both outcomes (CES-D: Δ*R*^2^ = .009, Cohen’s *f^2^* = .013; J-ZBI: Δ*R*^2^ = .011, Cohen’s *f^2^* = .014).

**Table 4.** Hierarchical Multiple Regression Analyses of Depressive Symptoms and Caregiving Burden (*N* = 1,611)

| **Predictor** | **CES-D, *B* [95% CI]** | ***p*** | **J-ZBI, *B* [95% CI]** | ***p*** |
|---|---|---|---|---|
| Caregiver age | −0.32 [−0.38, −0.27] | < .001 | −0.40 [−0.50, −0.29] | < .001 |
| Caregiver sex: Male | −0.46 [−1.42, 0.51] | .353 | −3.67 [−5.48, −1.87] | < .001 |
| Care recipient ADL/IADL | −0.10 [−0.195, −0.02] | .020 | −0.23 [−0.40, −0.06] | .008 |
| BPSD frequency | 0.26 [0.22, 0.30] | < .001 | 0.56 [0.49, 0.64] | < .001 |
| Dementia/MCI diagnosis: Yes | −1.64 [−2.76, −0.51] | .004 | −3.78 [−5.85, −1.70] | < .001 |
| Caregiving duration: 1–<3 years | −1.47 [−2.97, 0.03] | .055 | −0.73 [−3.80, 2.33] | .639 |
| Caregiving duration: 3–<5 years | −0.17 [−1.73, 1.39] | .833 | 1.83 [−1.35, 5.02] | .258 |
| Caregiving duration: 5–<10 years | −0.42 [−2.12, 1.27] | .624 | 1.78 [−1.59, 5.15] | .300 |
| Caregiving duration: ≥10 years | 0.90 [−1.35, 3.15] | .434 | 4.47 [0.10, 8.85] | .045 |
| Relationship: Father | −0.13 [−1.44, 1.18] | .842 | −0.82 [−3.34, 1.70] | .523 |
| Relationship: Spouse | 2.27 [−0.03, 4.56] | .053 | 5.77 [1.09, 10.45] | .016 |
| Relationship: Parent-in-law | −2.83 [−4.13, −1.52] | < .001 | −1.43 [−4.05, 1.18] | .283 |
| Relationship: Other | −3.70 [−5.77, −1.64] | < .001 | −6.62 [−10.43, −2.82] | < .001 |
| Living arrangement: Separate | −1.62 [−2.62, −0.62] | .001 | −4.85 [−6.77, −2.94] | < .001 |
| Class 2: Dual-attribution | 2.86 [1.49, 4.23] | < .001 | 5.62 [2.97, 8.26] | < .001 |
| Class 3: Neutral-attribution | 1.34 [0.30, 2.37] | .012 | 3.26 [1.29, 5.23] | .001 |

Note. Values are unstandardized regression coefficients (*B*) and HC3-robust 95% confidence intervals and *p*-values from Step 2 models. Reference categories: female caregiver; no dementia/MCI diagnosis; caregiving duration <1 year; mother; co-residence; Class 1 (dementia-oriented class). Step 1 included eight covariates; Step 2 additionally included latent class membership. *R*² and Δ*R*² are ordinary least-squares statistics; omnibus F-tests use HC3-robust covariance estimates. ADL/IADL = activities of daily living/instrumental activities of daily living; BPSD frequency = behavioral and psychological symptoms of dementia; CI = confidence interval; CES-D = Center for Epidemiologic Studies Depression Scale; J-ZBI = Japanese version of the Zarit Burden Interview. The *p*-values presented in the table are unadjusted for multiple comparisons.

With the dementia-oriented class (Class 1) as the reference category, both the dual-attribution class (Class 2) and the neutral-attribution class (Class 3) had higher CES-D scores (Class 2: *B* = 2.86, 95% CI [1.49, 4.23]; Class 3: *B* = 1.34, 95% CI [0.30, 2.37]) and J-ZBI scores (Class 2: *B* = 5.62, 95% CI [2.97, 8.26]; Class 3: *B* = 3.26, 95% CI [1.29, 5.23]). The reported 95% confidence intervals were calculated using HC3-robust standard errors without adjustment for multiple comparisons. All comparisons with Class 1 remained significant after Bonferroni correction of the pairwise comparison *p*-values within each outcome (all adjusted *p* < .05). No significant differences were observed between Classes 2 and 3 for either outcome (CES-D: adjusted mean difference = 1.52, 95% CI [−0.16, 3.21], Bonferroni-adjusted *p* = .091; J-ZBI: adjusted mean difference = 2.36, 95% CI [−0.92, 5.64], Bonferroni-adjusted *p* = .255)

## 4. DISCUSSION

The present study identified patterns of attributional understanding among family caregivers of people with cognitive decline using latent class analysis and examined whether these latent classes were associated with caregivers’ depressive symptoms and perceived caregiving burden after adjusting for relevant covariates. Latent class analysis identified three classes: the dementia-oriented class, the dual-attribution class, and the neutral-attribution class. Hierarchical multiple regression analyses revealed that even after adjusting for eight covariates, latent class membership was associated with caregivers’ depressive symptoms and perceived caregiving burden. Specifically, caregivers in the dementia-oriented class had significantly lower CES-D and J-ZBI scores than those in the other two classes. No significant difference was observed between the dual- and neutral-attribution classes for either outcome. These findings suggest that interpreting behavioral changes primarily as manifestations of dementia may be associated with fewer depressive symptoms and less perceived caregiving burden.

The three patterns of attributional understanding identified in this study suggest that dementia-related and person-related attributions cannot be fully understood as opposite ends of a single continuum. When caregivers understand behavioral changes as manifestations of dementia, they may be less likely to view those behaviors as intentional or to hold the person responsible for them (Iguchi, 2007). This understanding was reflected in the dementia-oriented class, which endorsed dementia-related attributions while rejecting person-related attributions. However, the dual-attribution class endorsed both types of attribution, indicating that attributing behavioral changes to dementia does not necessarily entail rejecting explanations related to the person’s personality or intentions. The neutral-attribution class, meanwhile, showed a mixture of agreement and neutral responses to dementia-related attribution items and predominantly neutral responses to person-related attribution items. This pattern suggests that caregivers may also differ in the extent to which they clearly endorse or reject causal explanations.

Previous qualitative research has highlighted the complexity and ambiguity of caregivers’ causal interpretations (Iguchi, 2007; Polk, 2005). The present findings suggest that caregivers’ attributional understanding cannot by fully captured by a dichotomy between dementia-related and person-related attributions but can be characterized by distinct patterns of endorsement of the two attributional directions. These findings extend previous qualitative observations of the complexity of caregivers’ causal interpretations by identifying such patterns quantitatively. Given the exploratory nature of this study, the three-class model was selected with an emphasis on interpretability and may serve as a starting point for understanding individual differences in caregivers’ attributional understanding.

Caregivers in the dual-attribution class reported more frequent behavioral and psychological symptoms of dementia (BPSD) than those in the other two classes. This finding suggests that caregivers who encounter BPSD more often may be more likely to interpret behavioral changes in terms of both dementia and the person’s longstanding personality or perceived intentions. Symptom severity and type may also matter. Hinton et al. (2009) suggested that the severity of BPSD may be relevant to caregivers’ causal attributions, and Tarrier et al. (2002) found that noncognitive symptoms were more likely than cognitive symptoms to be attributed to causes that were personal to or controllable by the person with dementia. In the present study, endorsement patterns within each class were broadly similar across the eight behavioral changes assessed. Assessing attributions and symptom frequency across a wider range of behavioral changes would reveal whether caregivers are more likely to endorse both types of attribution for particular symptoms they encounter frequently and whether these patterns distinguish additional classes in future research.

Caregivers in the neutral-attribution class less often reported that the care recipient had received a dementia-related diagnosis than those in the other two classes. Understanding of dementia may help caregivers make sense of behavioral changes (Stokes et al., 2014). One possibility is that caregivers in this class had fewer opportunities to learn how dementia might contribute to the specific changes they observed in everyday care.

A notable finding was that caregivers in the dementia-oriented class reported fewer depressive symptoms and less perceived caregiving burden than those in the dual-attribution class (Class 2), even though both classes strongly endorsed dementia-related attributions. These differences persisted after adjustment for relevant covariates. Recognizing the role of dementia can coexist with mixed feelings about how to make sense of changes in a familiar person, particularly when those changes seem consistent with the person’s longstanding personality or apparent intentions (Iguchi, 2007). Attributions to causes perceived as personal or controllable have been associated with greater caregiving strain (Tarrier et al., 2002).

In the neutral-attribution class (Class 3), a neutral response was the most probable response across all eight person-related items (0.588–0.705), while the probability of agreeing with dementia-related items varied across behaviors (0.307–0.559). This pattern may reflect difficulty deciding how much dementia contributes to particular behavioral changes. Some caregivers may also have considered situational explanations, such as discomfort or a change in routine. The lower proportion of reported dementia or MCI diagnoses in this class raises the possibility that some families had less opportunity to discuss how dementia might explain the changes they observed. Caregivers in the neutral-attribution class nevertheless reported more depressive symptoms and greater perceived caregiving burden than those in the dementia-oriented class after adjustment for covariates, including diagnosis and BPSD frequency. This suggests that limited endorsement of person-related attributions may be insufficient on its own. A clearer dementia-related interpretation may help caregivers make sense of behavioral changes and decide how to respond (Polk, 2005; Stokes et al., 2014). Taken together, the findings suggest that lower caregiver distress is associated with a pattern of stronger dementia-related attributions and weaker person-related attributions.

Overall, the observed associations highlight the importance of considering combinations of dementia-related and person-related attributions when examining caregivers’ attributional understanding and psychological well-being. Assessing how caregivers interpret behavioral changes may therefore provide a useful perspective for understanding their psychological difficulties and identifying their support needs.

### Limitations and Future Directions

This study has several limitations. First, because this study was cross-sectional, causal relationships between caregivers’ attributional understanding and their psychological well-being cannot be determined. Although latent classes of attributional understanding were associated with depressive symptoms and perceived caregiving burden, it remains unclear whether attributional understanding influences psychological well-being, whether psychological well-being shapes caregivers’ interpretations of behavioral changes, or whether both are affected by other caregiving-related factors. Future longitudinal studies would be necessary to examine these relationships over time. Second, there are limitations regarding the wording and measurement of the attributional understanding items. This study assessed caregivers’ endorsement of dementia-related and person-related attributions for comparable behavioral changes. However, person-related attributions included both personality and intentionality, which could not be distinguished using the present items. Future studies should refine and validate these items and examine whether the identified latent class patterns can be replicated in other caregiver samples. Third, the identified classes depend on the selected latent class model, and assigning caregivers to their most likely class may introduce classification error. Future studies should examine the robustness of the class structure and account for classification uncertainty when investigating associations with external variables. Finally, this study did not directly measure caregivers’ subjective uncertainty, attributions of responsibility, emotional responses, or changes in interpretation over time. These processes may help explain the associations between attributional understanding and psychological well-being but could not be examined in the present study. Future studies should investigate these processes and how caregivers’ interpretations change across caregiving situations and over time.

## Conclusion

This study identified three patterns of attributional understanding among family caregivers of people with dementia: the dementia-oriented, dual-attribution, and neutral-attribution classes. Caregivers in the dementia-oriented class had lower levels of depressive symptoms and perceived caregiving burden than those in the other two classes, even after adjusting for relevant covariates, although the additional explained variance was small. These findings suggest that different combinations of dementia-related and person-related attributions may be associated with caregivers’ psychological well-being. Understanding how family caregivers interpret behavioral changes may therefore provide a useful perspective for caregiver support, although further research is needed to clarify the mechanisms underlying these associations.

## Acknowledgments

We would like to thank all the family caregivers who participated in this study. We also thank Enago (www.enago.com) for English language editing.

## Declaration of Generative AI Use

During the preparation of this manuscript, ChatGPT (OpenAI; multiple model versions, including GPT-6.2) was used to assist with R coding for statistical analyses, English language editing and refinement of manuscript structure. The authors reviewed and verified the outputs and take full responsibility for the final manuscript.

## Data availability statement

The data that support the findings of this study are not available for sharing due to ethical restrictions.

## Appendix 1. Items Assessing Family Caregivers’ Attributional Understanding

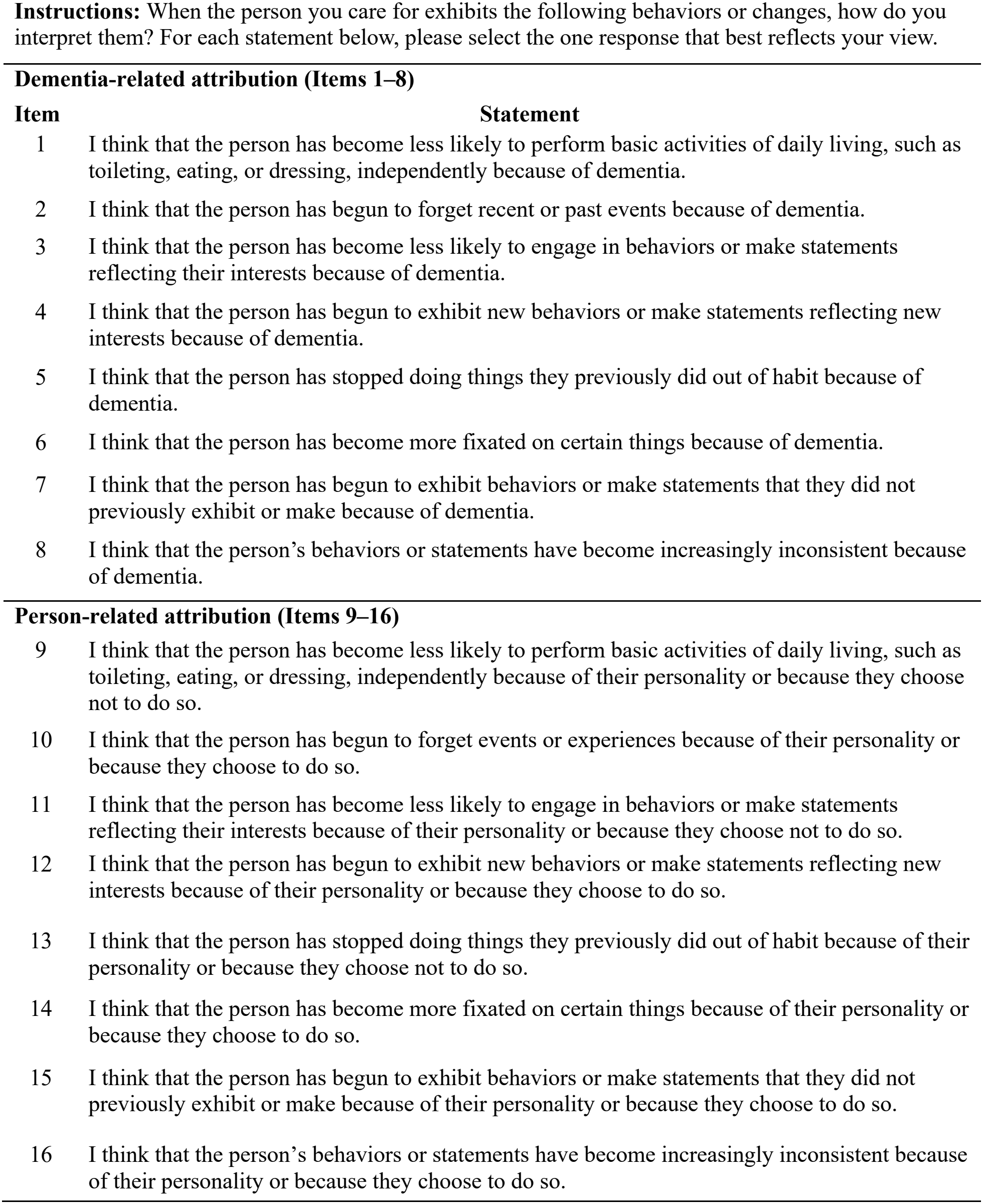

| **Instructions:** When the person you care for exhibits the following behaviors or changes, how do you interpret them? For each statement below, please select the one response that best reflects your view. |  |
| **Dementia-related attribution (Items 1–8)** |  |
| **Item** | **Statement** |
|---|---|
| 1 | I think that the person has become less likely to perform basic activities of daily living, such as toileting, eating, or dressing, independently because of dementia. |
| 2 | I think that the person has begun to forget recent or past events because of dementia. |
| 3 | I think that the person has become less likely to engage in behaviors or make statements reflecting their interests because of dementia. |
| 4 | I think that the person has begun to exhibit new behaviors or make statements reflecting new interests because of dementia. |
| 5 | I think that the person has stopped doing things they previously did out of habit because of dementia. |
| 6 | I think that the person has become more fixated on certain things because of dementia. |
| 7 | I think that the person has begun to exhibit behaviors or make statements that they did not previously exhibit or make because of dementia. |
| 8 | I think that the person’s behaviors or statements have become increasingly inconsistent because of dementia. |
| **Person-related attribution (Items 9–16)** |  |
| 9 | I think that the person has become less likely to perform basic activities of daily living, such as toileting, eating, or dressing, independently because of their personality or because they choose not to do so. |
| 10 | I think that the person has begun to forget events or experiences because of their personality or because they choose to do so. |
| 11 | I think that the person has become less likely to engage in behaviors or make statements reflecting their interests because of their personality or because they choose not to do so. |
| 12 | I think that the person has begun to exhibit new behaviors or make statements reflecting new interests because of their personality or because they choose to do so. |
| 13 | I think that the person has stopped doing things they previously did out of habit because of their personality or because they choose not to do so. |
| 14 | I think that the person has become more fixated on certain things because of their personality or because they choose to do so. |
| 15 | I think that the person has begun to exhibit behaviors or make statements that they did not previously exhibit or make because of their personality or because they choose to do so. |
| 16 | I think that the person’s behaviors or statements have become increasingly inconsistent because of their personality or because they choose to do so. |

